# Learning from expert disagreement: Reduced-montage EEG classification of harmful brain activity with patient-level conformal uncertainty

**DOI:** 10.64898/2026.12.01.26369358

**Authors:** Ammar Ibrahim Shihab, Ibrahim A. Ibrahim

## Abstract

Expert EEG readers often disagree on seizures and ictal–interictal injury continuum (IIIC) patterns, and many intensive care units can only use reduced-electrode EEG. Existing classifiers learn from majority labels on full montages and give no calibrated uncertainty. Using the public HMS Harmful Brain Activity Classification dataset (Kaggle; 17,089 recordings, 1,950 patients, six classes), we trained an 18-channel bipolar CNN–Transformer on expert vote distributions (KL-divergence loss) and compared it with majority-label training and EEGNet. We evaluated fixed reduced montages (2–8 channels) and a concrete selector that learns 2–10 channels, applied temperature scaling, and compared four split-conformal methods, including patient-level calibration. We also introduce plausible-set coverage, the share of prediction sets containing every class that received at least 25% of expert votes. Evaluation used patient-grouped 5-fold cross-validation. Vote-distribution training reached KL 0.586 ± 0.047 and macro-AUROC 0.920 ± 0.014, versus 0.607 ± 0.035 and 0.916 ± 0.015 with majority labels; the difference was not significant after calibration. An 8-channel temporal-chain montage retained 98.0% of full-montage macro-AUROC (0.902), and a learned subset using 6.8 distinct channels retained 98.2% (0.903). Naive conformal prediction covered 90.1% of windows but only 55.0% for the worst-decile patients; patient-level calibration raised these to 91.9% and 62.3% (mean set size 1.97). Set size correlated with expert vote entropy (Spearman *ρ* = 0.34). An 8-channel hairline montage keeps nearly all full-montage performance, supporting automated reading of rapid-response EEG. Patient-level conformal calibration improves, but does not guarantee, coverage for the hardest patients.

**Author summary:** In intensive care, brain-wave recordings (EEG) are checked for seizures and seizure-like patterns, but even experts often disagree on what they see, and many hospitals can only place a few electrodes quickly. We asked whether a computer model could still read these recordings well with fewer electrodes, learn from the disagreement between experts instead of ignoring it, and say honestly when it is unsure. Using about 17,000 public recordings from 1,950 patients, we found that eight electrodes around the hairline, the layout used by quick-application headbands, kept 98% of the accuracy of the full 19-electrode cap. Training on the full spread of expert votes helped mostly before the model’s confidence was adjusted. We also made the model return a short list of possible patterns instead of one answer, with the list tuned to be correct for about 90% of recordings. This held on average, but for the hardest patients the list was right only about 55% of the time; tuning it per patient raised this to 62%, which shows that per-patient reliability is still an open problem. Our code runs on free cloud GPUs, so others can repeat and extend these tests.

## Introduction

Guidelines advise continuous EEG (cEEG) monitoring for critically ill patients who may have non-convulsive seizures, because most of these seizures produce no visible clinical sign [1, 2]. Beyond seizures, the American Clinical Neurophysiology Society (ACNS) terminology defines rhythmic and periodic patterns such as lateralized and generalized periodic discharges (LPD, GPD) and rhythmic delta activity (LRDA, GRDA) [3]. Together these patterns form the ictal–interictal injury continuum (IIIC); their presence raises the risk of seizures and secondary brain injury [4] and frequently drives the decision to intensify antiseizure therapy.

Two practical barriers limit cEEG. First, reading IIIC patterns is subjective: even experts agree only moderately, and agreement varies by pattern [5]. Second, full 10–20 recordings need trained technologists, so many hospitals use rapid-response or reduced-electrode systems. Reducing the montage from 21 to 8 electrodes lowered expert seizure-detection sensitivity from 0.76 to 0.65 in one study [6], while a multicentre study of a 10-electrode rapid-response headband found that most seizures were still captured [7]. How much information each electrode carries for the full six-class IIIC problem, and how an automated reader degrades as electrodes are removed, remains unquantified.

Deep learning has reached expert-level IIIC classification on large private cohorts [8], and the release of the HMS Harmful Brain Activity Classification dataset on Kaggle [9] made about 1,950 patients with multi-expert votes public. Recent work on this dataset converts EEG into images and fine-tunes ImageNet backbones, reaching AUROCs of 0.93–0.97 and second place among 2,767 teams [10], or transfers a spectrogram CNN to an external ICU cohort [11]. These studies use the full montage, train on majority or vote-averaged targets, and report point predictions. A separate line of work shows that standard conformal prediction under-covers on EEG because patient distribution shift breaks the exchangeability assumption [12], and interpretable models show that IIIC classes form a continuum rather than isolated categories [13].

This creates a gap. A clinically deployable reader should (a) treat expert disagreement as information, since the continuum is real [13–15]; (b) work with the few electrodes a rapid-response system provides; and (c) return a small set of plausible patterns with a guarantee that holds for new patients, not only new windows. To our knowledge, no study addresses all three on a public dataset.

### Contributions

1. A systematic montage-reduction study for six-class IIIC classification, comparing fixed clinical layouts with a differentiable concrete selector that learns the best k electrodes (k = 2–10), and reporting per-class channel importance.
2. A controlled comparison of training on expert vote distributions (KL divergence) versus majority labels (cross-entropy), evaluated on calibration as well as discrimination, including a high-consensus subset. 3. A patient-level conformal framework (one calibration window per patient, and a patient-weighted alternative) evaluated against naive and class-conditional conformal prediction, with patient-averaged and worst-decile coverage.
3. Plausible-set coverage, a new metric that checks whether a prediction set contains every pattern that ≥ 25% of experts selected.
4. Open code that runs on free Kaggle GPUs with patient-grouped splits, so later studies can benchmark on identical folds.

## Related work

### Automated IIIC classification

SPaRCNet, trained on over 50,000 expert-labelled segments, matched expert performance on six IIIC classes [8]. Its training labels came from a pipeline that combined active learning with label spreading in an embedding space [16]. ProtoPMed-EEG added case-based explanations and showed that IIIC classes are connected by transitional patterns [13]. On the public HMS data, VIPEEGNet reached a private-leaderboard KL divergence of about 0.273 with a small fraction of the parameters of the winning entry [10], and Degano et al. validated a spectrogram CNN on a small Geneva ICU cohort [11]. All of these use 16–18 bipolar channels.

### Learning from annotator disagreement

In label distribution learning, the model is fitted to the proportion of annotators who chose each class rather than to a single label [15]. In vision, training on full human label distributions improved robustness and calibration over majority labels [14]. In IIIC classification, vote proportions have been used as targets in the Kaggle competition, but their effect on calibration, and their use as an evaluation target for uncertainty, has not been studied in a controlled ablation.

### Reduced montages and channel selection

When human experts read reduced montages, clinical studies find that some sensitivity is lost, though usually not much [6, 7]. In machine learning, channel selection is usually done by filter scores or post-hoc pruning. Concrete selection [17], built on the Gumbel-softmax relaxation [18], instead learns a discrete subset end-to-end with the classifier, so the subset is chosen for the task rather than by a proxy.

### EEG foundation models

Large pre-trained EEG encoders, including BIOT [19], LaBraM [20] and CBraMod [21], are designed to transfer representations across recording setups and electrode layouts. Three 2026 benchmarks found that specialist models trained from scratch remain competitive, that linear probing is often insufficient, and that larger models do not reliably generalize better [22–24]. We therefore build a compact specialist model and leave foundation-model fine-tuning as a comparison for future work.

### Conformal prediction under patient shift

When calibration and test samples are exchangeable, split conformal prediction guarantees coverage in finite samples without distributional assumptions [25, 26]. Least-ambiguous set-valued classifiers [27] and adaptive prediction sets [28] are the standard score functions. Reweighting calibration scores corrects for covariate shift [29], and hierarchical variants keep sets valid when samples are nested within groups such as patients [30]. Chatterjee et al. showed that naive conformal prediction under-covers on EEG seizure classification and that personalized calibration recovers over 20 percentage points of coverage [12]. Their study used hard labels; we evaluate coverage against both the majority label and the full set of expert-plausible labels.

## Materials and methods

Reporting follows the TRIPOD+AI checklist for prediction models that use machine learning [31]. The pipeline is: raw EEG → bipolar pre-processing → channel selection (fixed or learned) → shared CNN encoder → Transformer → vote-distribution output → temperature scaling → conformal prediction set.

### Dataset

We used the training portion of the HMS Harmful Brain Activity Classification dataset [9], released on Kaggle by Harvard Medical School and Massachusetts General Hospital. It contains EEG from about 1,950 hospitalized patients recorded with 19 scalp electrodes (10–20 system) and one EKG lead at 200 Hz. Each annotated sample is a 50-s window whose central 10 s were reviewed by one or more expert neurophysiologists. For each window the dataset gives vote counts for six classes: seizure, LPD, GPD, LRDA, GRDA and other.

Recordings contain several overlapping annotated sub-windows. To avoid near-duplicate samples, we kept one window per recording: the middle annotated sub-window by time. Windows with zero votes were removed. Table 1 reports the resulting number of recordings, patients, class distribution and vote counts. Data are de-identified and publicly released; use followed the competition rules.

**Table 1.** Cohort after selecting one 50-s window per recording.

| **Item** | **Value** |
|---|---|
| Annotated rows in train.csv | 106,800 |
| Recordings (one window each) | 17,089 |
| Patients | 1,950 |
| Majority label: Seizure / LPD / GPD / LRDA / GRDA / Other | 2,741 / 2,599 / 1,816 / 955 / 1,838 / 7,140 |
| Median expert votes per window | 3 |
| High-consensus windows (≥ 10 votes) | 5,600 (32.8%) |

#### Ethics statement

This study is a retrospective secondary analysis of a publicly available, fully de-identified dataset. The authors did not recruit participants, had no contact with patients and had no access to identifying information. Data collection, de-identification and consent procedures were the responsibility of the original data providers; no additional ethical approval or informed consent was required for this analysis.

### Pre-processing

Missing samples were replaced by the channel mean. The 19 referential channels were converted to the 18-channel longitudinal bipolar (‘double banana’) montage: left and right temporal chains (Fp1–F7, F7–T3, T3–T5, T5–O1; Fp2–F8, F8–T4, T4–T6, T6–O2), left and right parasagittal chains (Fp1–F3, F3–C3, C3–P3, P3–O1; Fp2–F4, F4–C4, C4–P4, P4–O2) and two midline channels (Fz–Cz, Cz–Pz). Signals were notch-filtered at 60 Hz (Q = 30), band-pass filtered at 0.5–40 Hz (4th-order zero-phase Butterworth), resampled to 100 Hz, clipped to ±500 μV and divided by 50. Each sample is an 18 × 5,000 array covering the full 50 s.

### Montages

Five fixed montages and a learned montage were compared (Table 2).

**Table 2.** Montages compared.

| **Montage** | **Bipolar channels** | **Electrodes** | **Clinical analogue** |
|---|---|---|---|
| Full | 18 | 19 | Standard cEEG |
| Temporal chains | 8 | 10 (Fp1/2, F7/8, T3/4, T5/6, O1/2) | Circumferential rapid-response headbands [7] |
| Parasagittal chains | 8 | 10 | Reduced parasagittal cov-erage |
| Fronto-temporal | 4 | 6 | Forehead and hairline only |
| Frontal | 2 | 4 | Minimal forehead patch |
| Learned | *k* ∈ {2, 4, 6, 8, 10} | Data-driven | Optimal subset of size *k* |

### Model

#### Channel selection

Fixed montages index the bipolar channels. For learned montages, a concrete selector [17] holds logits *L* ∈ ℝ^*k*×18^. During training, each of the k output channels is a soft mixture of input channels drawn with the Gumbel-softmax relaxation [18]:

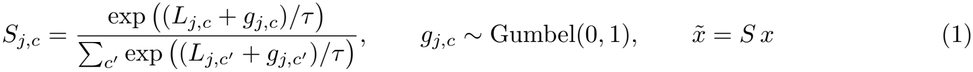

The temperature *τ* decays exponentially from 10 to 0.1 over training, so selections become one-hot. At inference, each row of S is the one-hot argmax. A penalty 0.1 ∑_*c*_ max (0, ∑_*j*_ *S*_*j,c*_ − 1) discourages selecting the same channel twice.

#### Encoder

Each selected channel passes through a shared 1-D CNN (four blocks of convolution with kernel 7, batch normalization, GELU and max-pooling with strides 4, 4, 4, 2; widths 32, 64, 96, 128), which turns 5,000 samples into 39 time tokens of dimension 128. A learned channel embedding (the selected rows of an 18 × 128 table, weighted by S) and a time embedding are added, so the model knows which electrode each token comes from. The k × 39 tokens enter a 2-layer pre-norm Transformer encoder [32] (4 heads, feed-forward width 512, dropout 0.1). Mean-pooled tokens feed a linear six-class head.

#### Baseline

EEGNet, adapted to 100 Hz and 50-s input (temporal kernel 64, F1 = 16, D = 2, F2 = 32), on the full montage.

### Training objectives

Let *v*_*i*_ be the vote counts for window *i* and *y*_*i*_ = *v*_*i*_ / ∑_*c*_ *v*_*i,c*_ the expert-vote distribution. The proposed objective is the KL divergence from the predicted distribution *p*_*i*_ to *y*_*i*_, which is also the competition metric:

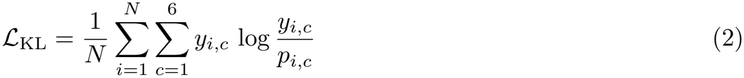

The comparison objective is cross-entropy against the majority class arg max_*c*_ *y*_*i,c*_, which discards disagreement. Augmentations: left–right hemisphere swap (p = 0.5; it maps lateralized patterns to lateralized patterns, so labels are unchanged), polarity inversion (p = 0.5) and a random time shift of ±1 s.

### Calibration and conformal prediction

A single temperature T was fitted on the calibration half of each fold by minimizing KL divergence to expert votes (temperature scaling [34]). Conformal prediction used the least-ambiguous score *s*_*i*_ = 1 − *p*_*i*_(*ŷ*_*i*_), where *ŷ*_*i*_ is the majority label. With miscoverage *α* = 0.10, the threshold 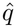 is the ⌈(*n* + 1)(1 − *α*)⌉-th smallest calibration score, and the prediction set is

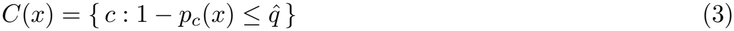

Four variants were compared:

1. **Naive:** all calibration windows, treated as exchangeable.
2. **Mondrian:** a separate threshold per class.
3. **Patient-weighted:** a weighted quantile in which each patient carries equal total weight, with the test point weighted as the mean.
4. **Patient-level:** one randomly drawn window per calibration patient, which restores exchangeability at the patient level; results are averaged over 20 draws.

#### Plausible-set coverage

Let *A*_*i*_ = {*c* : *y*_*i,c*_ ≥ 0.25} be the classes that at least a quarter of experts chose. A set is plausible-correct when *A*_*i*_ ⊆ *C*(*x*_*i*_). This rewards sets that include genuine alternatives and penalizes overconfident singletons on ambiguous windows.

### Evaluation protocol

Windows were split into five folds with GroupKFold on patient ID, so no patient appears in more than one fold. Within each training split, 10% of patients were held out for early stopping. Each validation fold was split by patient into a calibration half (temperature and conformal thresholds) and a test half (all reported metrics), so calibration and test patients never overlap.

Point metrics: KL divergence, macro-AUROC (one-vs-rest against the majority label), balanced accuracy, macro-F1, per-class sensitivity, expected calibration error (ECE, 15 bins) and Brier score against the vote distribution. We also report metrics on a high-consensus subset (≥ 10 votes). Set metrics: majority-label coverage, patient-averaged coverage, 10th-percentile (worst-decile) patient coverage, plausible-set coverage, mean set size, singleton rate and the Spearman correlation between set size and vote entropy. Channel importance was measured by occlusion: each bipolar channel of the full-montage model was set to zero in turn, and the drop in predicted probability of the majority class was averaged per class.

For each metric we give the mean and standard deviation over the five folds. Confidence intervals come from 1,000 patient-level bootstrap resamples of the pooled test halves. Models were compared with a paired patient-level bootstrap of the metric difference against the full-montage KL model, with Holm correction for multiple comparisons.

### Implementation

PyTorch, AdamW (learning rate 10^−3^, weight decay 10^−2^), one-cycle schedule with 10% warm-up, batch size 64, 15 epochs, mixed precision and gradient clipping at 1.0. Learned-selector models were checkpointed only in the second half of training, after selections had hardened. All 12 experiments ran in one 370-minute session on a free Kaggle Tesla T4 GPU. Code is available at https://github.com/ammari-art/hms-eeg-reduced-montage-conformal.

## Results

All results come from one complete run on a Kaggle Tesla T4 GPU (12 experiments × 5 patient-grouped folds, 370 min). Values are mean ± SD over the five folds, computed on the patient-disjoint test halves.

### Cohort

In the analysed cohort (Table 1), ‘Other’ was the majority label in 41.8% of windows and LRDA in only 5.6%.

### Learning from expert disagreement (RQ1)

Training on vote distributions gave a small advantage over majority-label training that was clear before calibration and on high-consensus windows, but not significant after temperature scaling (Table 3). After calibration, the KL model reached KL 0.586 versus 0.607 for cross-entropy (paired bootstrap ΔKL −0.020, 95% CI −0.039 to 0.004; p = 0.082, Holm-adjusted p = 0.90) with similar macro-AUROC (0.920 vs 0.916; Δ 0.004, 95% CI −0.001 to 0.010). Before calibration the gap was larger (KL 0.598 vs 0.644), and on high-consensus windows it was 0.382 versus 0.436. EEGNet was far weaker than both (KL 0.917, macro-AUROC 0.821; ΔKL +0.328, 95% CI 0.286 to 0.374, p < 0.001).

**Table 3.**
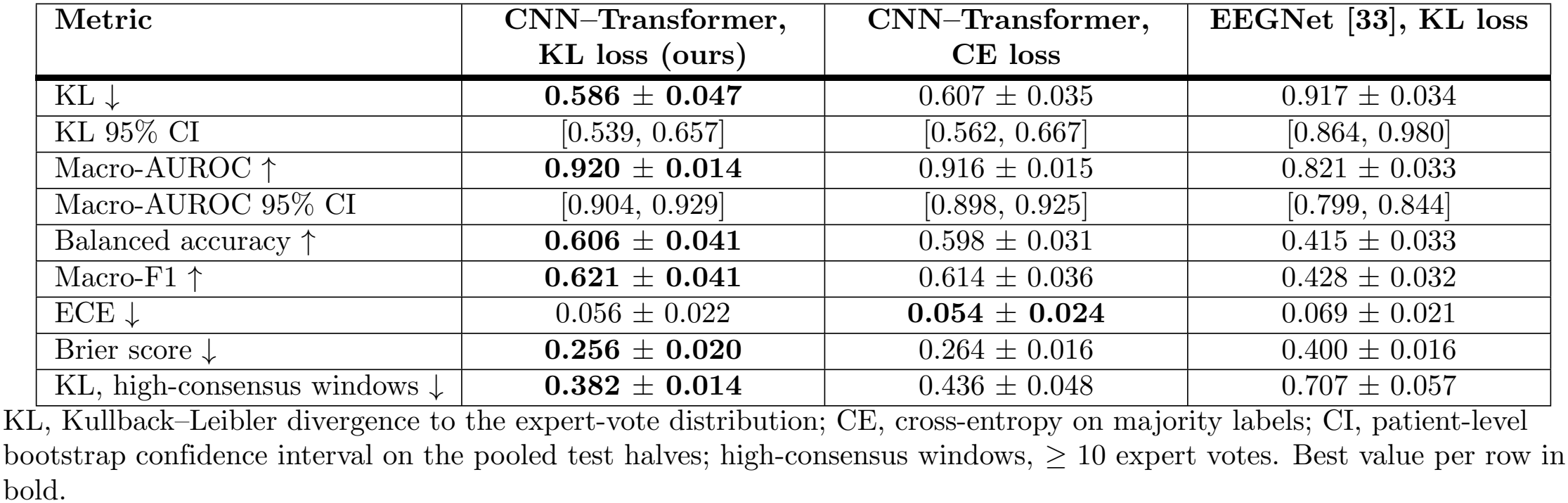
Full-montage models (18 bipolar channels). KL, ECE and Brier score after temperature scaling; mean ± SD over five folds.

Temperature scaling, which was fitted to minimize KL divergence, lowered KL for every model (KL model 0.598 → 0.586; CE model 0.644 → 0.607) but raised top-label ECE for the KL model (0.038 → 0.056). Matching the full vote distribution and calibrating the single most likely class are therefore different targets.

LRDA was the hardest class for every model (sensitivity ≤ 0.27; Table 4), and the cross-entropy model detected seizures slightly more often (0.705 vs 0.661) while the KL model detected GPD and LPD more often.

**Table 4.** Per-class sensitivity (majority label as reference).

| **Model** | **Seizure** | **LPD** | **GPD** | **LRDA** | **GRDA** | **Other** |
|---|---|---|---|---|---|---|
| Full18, KL | 0.661 ± 0.072 | 0.581 ± 0.140 | 0.747 ± 0.119 | 0.266 ± 0.147 | 0.526 ± 0.113 | 0.852 ± 0.047 |
| Full18, CE | 0.705 ± 0.075 | 0.555 ± 0.172 | 0.702 ± 0.112 | 0.212 ± 0.035 | 0.562 ± 0.061 | 0.855 ± 0.040 |
| EEGNet, KL | 0.321 ± 0.058 | 0.159 ± 0.093 | 0.603 ± 0.116 | 0.074 ± 0.032 | 0.482 ± 0.109 | 0.851 ± 0.050 |
| Temporal chains (8), KL | 0.633 ± 0.062 | 0.554 ± 0.090 | 0.692 ± 0.078 | 0.238 ± 0.079 | 0.480 ± 0.150 | 0.857 ± 0.048 |
| Parasagittal chains (8), KL | 0.641 ± 0.075 | 0.450 ± 0.188 | 0.685 ± 0.080 | 0.183 ± 0.079 | 0.506 ± 0.055 | 0.844 ± 0.047 |
| Fronto-temporal (4), KL | 0.504 ± 0.118 | 0.490 ± 0.179 | 0.710 ± 0.055 | 0.211 ± 0.136 | 0.496 ± 0.049 | 0.818 ± 0.041 |
| Learned *k* = 10, KL | 0.600 ± 0.100 | 0.483 ± 0.192 | 0.660 ± 0.214 | 0.157 ± 0.082 | 0.550 ± 0.074 | 0.869 ± 0.032 |
| Learned *k* = 4, KL | 0.502 ± 0.141 | 0.308 ± 0.050 | 0.597 ± 0.224 | 0.067 ± 0.043 | 0.449 ± 0.085 | 0.860 ± 0.061 |

Mean ± SD over five patient-grouped folds.

### Montage reduction (RQ2)

The 8-channel temporal-chain montage, the layout of circumferential rapid-response headbands, kept 98.0% of full-montage macro-AUROC (0.902 vs 0.920), and every reduction was statistically significant but small down to 8 channels (Table 5, Fig 1). With 4 channels the model kept 94.9% (fronto-temporal), and with 2 channels about 92%. The temporal chains beat the parasagittal chains at equal size (AUROC 0.902 vs 0.893; LPD sensitivity 0.554 vs 0.450).

**Table 5.** Reduced montages. Δ is the paired patient-level bootstrap difference from the full 18-channel KL model.

| **Montage** | **Distinct channels** | **KL** ↓ | **Macro-AUROC** ↑ | **Retained** | **ECE** ↓ | Δ **AUROC [95% CI]** |
|---|---|---|---|---|---|---|
| Full | 18 | 0.586 ± 0.047 | 0.920 ± 0.014 | 100% | 0.056 ± 0.022 | – |
| Temporal chains | 8 | 0.660 ± 0.047 | 0.902 ± 0.021 | 98.0% | 0.064 ± 0.039 | −0.020 [−0.030, −0.011] |
| Parasagittal chains | 8 | 0.674 ± 0.060 | 0.893 ± 0.012 | 97.1% | 0.068 ± 0.009 | −0.026 [−0.033, −0.018] |
| Fronto-temporal | 4 | 0.745 ± 0.126 | 0.873 ± 0.050 | 94.9% | 0.060 ± 0.034 | −0.046 [−0.062, −0.035] |
| Frontal | 2 | 0.812 ± 0.078 | 0.846 ± 0.041 | 92.0% | 0.073 ± 0.043 | −0.077 [−0.095, −0.062] |
| Learned, *k* = 10 | 6.8 | 0.642 ± 0.075 | 0.903 ± 0.022 | 98.2% | 0.062 ± 0.025 | −0.015 [−0.024, −0.007] |
| Learned, *k* = 8 | 5.2 | 0.674 ± 0.039 | 0.895 ± 0.017 | 97.3% | 0.073 ± 0.017 | −0.023 [−0.030, −0.015] |
| Learned, *k* = 6 | 3.2 | 0.722 ± 0.084 | 0.879 ± 0.025 | 95.5% | 0.060 ± 0.022 | −0.040 [−0.051, −0.030] |
| Learned, *k* = 4 | 2.2 | 0.795 ± 0.034 | 0.857 ± 0.008 | 93.2% | 0.059 ± 0.010 | −0.064 [−0.076, −0.053] |
| Learned, *k* = 2 | 1.6 | 0.812 ± 0.077 | 0.848 ± 0.016 | 92.2% | 0.076 ± 0.019 | −0.071 [−0.087, −0.056] |

Mean ± SD over five folds. For learned subsets, the number of distinct channels is the mean over folds. Retained, macro-AUROC as a share of the full montage; Δ AUROC, difference from the full montage. All differences have Holm-adjusted *p* < 0.001.

**Fig 1.** Discrimination and fit against the number of electrodes. Macro-AUROC (left) and KL divergence (right) against the number of distinct bipolar channels, mean ± SD over five folds. Learned subsets are plotted at the mean number of distinct channels the selector actually used.

Calibration was preserved under montage reduction: no reduced montage changed ECE significantly (all Holm-adjusted p ≥ 0.65).

The concrete selector often chose the same channel more than once, so a learned model with nominal size k used fewer distinct channels (Table 6): on average 1.6, 2.2, 3.2, 5.2 and 6.8 for k = 2, 4, 6, 8 and 10. Compared at the number of distinct channels actually used, the learned subsets matched or slightly exceeded fixed clinical montages: 6.8 learned channels reached macro-AUROC 0.903, equal to the 8-channel temporal montage, and 3.2 learned channels reached 0.879, above the 4-channel fronto-temporal montage (0.873).

**Table 6.** Channels chosen by the concrete selector. Number of folds (out of 5) in which each channel was selected.

| **Selector size** | **Distinct channels per fold** | **Most frequently selected channels** |
|---|---|---|
| *k* = 2 | 2, 1, 1, 2, 2 | T3–T5 (3/5) |
| *k* = 4 | 2, 2, 2, 2, 3 | T4–T6 (3/5); T3–T5, F4–C4 (2/5) |
| *k* = 6 | 3, 3, 4, 3, 3 | T3–T5, T4–T6 (4/5); F3–C3 (3/5) |
| *k* = 8 | 6, 6, 4, 5, 5 | T3–T5 (5/5); C3–P3, T4–T6, C4–P4 (4/5) |
| *k* = 10 | 6, 7, 7, 7, 7 | T4–T6 (5/5); T3–T5, F4–C4, C3–P3, F3–C3, F7–T3 (4/5) |

The selector consistently favoured the mid-temporal channels (T3–T5, T4–T6) and the central parasagittal channels (F3–C3, F4–C4, C3–P3, C4–P4). It never chose a frontopolar parasagittal channel (Fp1–F3, Fp2–F4) or an occipital channel, and chose a midline channel (Fz–Cz) in only 2 of 5 folds at k = 10.

### Channel importance

Occlusion of single channels in the full-montage model showed that generalized patterns relied on frontal and central parasagittal and midline channels, while LRDA relied on no single channel (Fig 2). GPD was most affected by zeroing F4–C4 (−0.093 in majority-class probability), F3–C3 (−0.079) and Fz–Cz (−0.061); GRDA by F4–C4 (−0.052), Fz–Cz (−0.049) and F3–C3 (−0.045). Seizure depended most on the midline (Fz–Cz −0.045, Cz–Pz −0.042) and on the anterior parasagittal channels (Fp2–F4 and Fp1–F3, −0.036 each). LPD depended most on Fp2–F8 (−0.030). For LRDA, zeroing almost any channel slightly increased its probability, consistent with the low LRDA sensitivity in Table 4.

**Fig 2.** Channel occlusion in the full 18-channel KL model. Drop in predicted probability of the expert-majority class when each bipolar channel is set to zero, test halves of all folds. Positive values (red) mean the channel supports that class.

### Conformal prediction under patient shift (RQ3)

At a 90% target, every method reached nominal coverage on average, but coverage for the worst-decile patients stayed far below it (Table 7). For the full-montage KL model, naive conformal prediction covered 90.1% of test windows but only 55.0% for the 10th-percentile patient. Patient-level calibration raised these to 91.9% and 62.3%, and patient-weighted calibration to 91.8% and 63.7%, at a cost of 0.18 extra classes per set (1.79 → 1.97). Plausible-set coverage rose from 82.1% to 85.3%. Set size correlated positively with expert vote entropy (*ρ* = 0.33–0.34).

**Table 7.** Conformal prediction at *α* = 0.10. Coverage values are mean ± SD over five folds; set size and singleton rate are means.

| **Model** | **Method** | **Coverage** | **Patient cov.** | **Worst-decile cov.** | **Plausible-set cov.** | **Set size** | **Singleton** | *ρ* |
|---|---|---|---|---|---|---|---|---|
| Full18 KL | Naive | 0.901 ± 0.021 | 0.877 ± 0.031 | 0.550 ± 0.112 | 0.821 ± 0.032 | 1.79 | 0.443 | 0.332 |
| Full18 KL | Mondrian | 0.895 ± 0.019 | 0.887 ± 0.020 | 0.592 ± 0.077 | 0.803 ± 0.032 | 1.98 | 0.376 | 0.292 |
| Full18 KL | Patient-weighted | 0.918 ± 0.013 | 0.896 ± 0.024 | **0.637 ± 0.093** | 0.852 ± 0.019 | 1.95 | 0.377 | 0.342 |
| Full18 KL | Patient-level | 0.919 ± 0.015 | 0.898 ± 0.023 | 0.623 ± 0.086 | **0.853 ± 0.021** | 1.97 | 0.373 | 0.342 |
| Temporal 8 KL | Patient-level | 0.917 ± 0.021 | 0.898 ± 0.017 | 0.611 ± 0.083 | 0.856 ± 0.026 | 2.22 | 0.274 | 0.301 |
| Learned *k* = 10 KL | Patient-level | 0.921 ± 0.008 | 0.900 ± 0.017 | 0.633 ± 0.073 | 0.858 ± 0.014 | 2.19 | 0.313 | 0.315 |

Patient cov., coverage averaged over patients; worst-decile cov., coverage of the 10th-percentile patient; plausible-set cov., share of sets containing every class chosen by ≥ 25% of experts; singleton, rate of single-class sets; *ρ*, Spearman correlation between set size and expert vote entropy.

Across all 12 models, the naive method already reached 88.8–92.9% marginal coverage. Patient-level calibration raised worst-decile coverage clearly for the three full-montage models (KL +7.3, CE +3.7, EEGNet +10.0 percentage points), but the effect was inconsistent for reduced montages (from −3.8 to +4.5 points). Fewer channels produced larger sets: 2.2 classes for the 8-channel temporal montage and 2.7–2.8 for 2-channel models.

### Comparison with published work

Cross-validated KL is not directly comparable with leaderboard KL, which Kaggle computes on a hidden test set with 3–20 annotators per window. VIPEEGNet reported a private-leaderboard KL of about 0.273. Our models have not yet been submitted for leaderboard scoring; this is planned as a late submission using the provided make_submission() function.

## Discussion

This study tested three ideas on 17,089 recordings from 1,950 patients: learning from expert disagreement, reducing the montage, and calibrating prediction sets at the patient level. The montage result was the strongest; the other two gave smaller, partly supported gains.

### Disagreement as signal

Training on vote distributions improved fit to expert votes mainly before calibration (KL 0.598 vs 0.644) and on high-consensus windows (0.382 vs 0.436). After temperature scaling the difference shrank to 0.020 and was not significant. Temperature scaling therefore recovers much of what soft-label training offers on in-distribution data, which partly qualifies findings from vision that full label distributions improve calibration. The cross-entropy model found slightly more seizures, while the KL model favoured periodic patterns, which fits the view that IIIC classes form a continuum and that a soft target spreads probability across neighbouring patterns. We also found that minimizing KL with a temperature raised top-label ECE, so studies should state which calibration target they optimize.

### How many electrodes are needed

An 8-channel temporal-chain montage kept 98% of full-montage macro-AUROC, a loss of 0.020 with no significant change in calibration. This supports automated reading on circumferential rapid-response headbands. For human readers, reducing from 21 to 8 electrodes cost 11 points of seizure sensitivity; our model lost 2.8 points (0.661 to 0.633) with the 8-channel temporal montage. Parasagittal coverage mattered less than temporal coverage overall but mattered for generalized patterns: occlusion and the learned selections both pointed to the central parasagittal channels for GPD and GRDA. The selector converged on the mid-temporal channels plus the central parasagittal channels, which suggests a minimal layout worth testing prospectively.

### Learned channel selection

The concrete selector found subsets that matched fixed clinical montages at equal numbers of distinct channels, but it often chose the same channel twice, so nominal k overstated the montage size. The duplicate penalty (weight 0.1) was too weak. Stronger penalties, or selection without replacement, should be used in future work, and learned montages should always be reported by distinct channels.

### Coverage must hold per patient

Marginal coverage was valid for every method, yet the 10th-percentile patient had only 55–64% coverage at a 90% target. Calibrating with one window per patient, or weighting patients equally, raised worst-decile coverage by about 7–9 points for the best model, which agrees with the shift problem described by Chatterjee et al. and with hierarchical conformal theory. It did not close the gap, and the gain was not consistent across reduced montages. Per-patient guarantees remain open; personalized or online recalibration on a patient’s first minutes of EEG is a natural next step.

### Clinical use

With the full montage, 37% of windows received a single-pattern set and the rest two or three patterns. A triage rule could deprioritize singleton sets of ‘other’ and route any set containing seizure or LPD to urgent review. Set size rose with expert disagreement (*ρ* ≈ 0.34), so larger sets flag the windows experts themselves find ambiguous.

### Limitations

- **Single source**. All data come from one hospital system; external validation on other centres and devices is needed. A seizure-only transfer test on CHB-MIT or the Siena Scalp EEG database is a feasible next step.
- **Simulated montages**. Reduced montages were derived from full recordings, not recorded with headband hardware.
- **One window per recording and one seed**. Each model was trained once per fold with a fixed seed; repeated seeds would narrow the uncertainty around small differences such as the KL-versus-CE comparison.
- **Weak LRDA learning**. LRDA sensitivity was at most 0.27, limiting conclusions for that class.
- **Duplicate selections**. The concrete selector’s duplicate channels complicate its comparison with fixed montages.
- **Conformal labels**. Coverage guarantees refer to the majority label; plausible-set coverage is empirical.
- **No leaderboard score yet** and no foundation-model comparison.

## Conclusion

On 17,089 EEG recordings from 1,950 critically ill patients, an 8-channel temporal-chain montage kept 98% of the full montage’s ability to separate seizures and IIIC patterns (macro-AUROC 0.902 vs 0.920) without loss of calibration. Training on expert vote distributions gave a small advantage that was clear before calibration and on high-consensus windows but not after temperature scaling. Patient-level conformal calibration raised worst-decile patient coverage from 55% to 62–64% at a cost of 0.2 extra classes per set, but per-patient guarantees remain unmet. Code and fold assignments are released so the benchmark can be reproduced on identical patient splits.

## Data Availability

No data were generated by this study. The following existing data source was used: the HMS – Harmful Brain Activity Classification dataset from Kaggle, available via https://www.kaggle.com/competitions/hms-harmful-brain-activity-classification. The data are third-party data and are available to any researcher who creates a free Kaggle account and accepts the dataset's terms of use the authors had no special access privileges. All code used for preprocessing, model training, calibration, conformal prediction and statistical analysis is openly available at https://github.com/ammari-art/hms-eeg-reduced-montage-conformal, and the complete executed run with logs and output tables is available at https://www.kaggle.com/code/ammaridr/notebook221ab9193b.

https://github.com/ammari-art/hms-eeg-reduced-montage-conformal

https://www.kaggle.com/competitions/hms-harmful-brain-activity-classification

## Acknowledgments

We thank the expert neurophysiologists who annotated the HMS dataset and Kaggle for providing free GPU time.

